# Do e-cigarette and cigarette risks multiply? Evidence against multiplicativity and the limits of imputing dual-use risk in multivariate observational studies

**DOI:** 10.64898/2026.12.17.26370824

**Authors:** Gal Cohen, Steven Cook

## Abstract

**Introduction:** Whether dual use (DU) of e-cigarettes (EC) and combusted cigarettes (CC) adds to the harm of smoking matters for judging the overall impact of EC. Many observational studies use multivariate models that enter EC and CC use as separate terms without estimating DU directly or testing for an EC × CC interaction. Such models assume, rather than show, that EC and CC effects multiply in dual users. On that assumption, a recent meta-analysis filled in the DU-versus-CC odds ratio for 58 of its 125 entries by substituting each study’s EC odds ratio and confidence interval.

**Aims and Methods:** We test how well the EC odds ratio predicts the measured DU-versus-CC odds ratio (OR) in the 41 of 125 entries from stratified (segmented) studies reporting all three ORs, and examine why it fails using PATH data (Waves 5 to 8), comparing exclusive smokers who began vaping by the next wave with matched controls.

**Results:** Imputation would have overstated the excess disease odds of dual use over smoking 2.4-fold (25% against 10% measured, in the same 41 entries). A pooled test on the full odds scale, which also includes non-tobacco background risk, confirmed the shortfall (ratio 0.89, 95% CI 0.82 to 0.97). EC use within DU was bimodal: 48% of dual users vaped daily, while 34% vaped on fewer than 10 days per month. Among smokers who began vaping, 66% of daily vapers quit or at least halved their cigarette consumption, against 20% of those vaping fewer than 10 days per month and 24% of matched controls who did not vape.

**Conclusions:** EC and CC exposures combine sub-multiplicatively within existing observational studies, and daily EC use displaces cigarette consumption. DU risk relative to CC use must be measured within mutually exclusive (stratified) exposure groups, separating daily from non-daily EC use, against a matched comparator; it cannot be recovered from a coefficient estimated across them.

**Implications:** Substituting the EC odds ratio for the DU-versus-CC odds ratio overstates the incremental impact of dual use vs. exclusive smoking by more than twofold and does not accurately describe either of the two DU modes. Primary studies can remove the need for imputation by reporting mutually exclusive exposure groups (never, exclusive CC, exclusive EC, DU and former use) with cigarette consumption and vaping frequency reported within each, compared against balanced comparators. How daily vaping modifies dual-use risk over time remains a central question and will inform whether labeling should suggest daily EC use when switching.

## 1 Introduction

In 2023, approximately 14.6 million US adults used electronic cigarettes (EC).^1^ As more adults have switched from smoking to vaping over the past decade, the ratio of dual users to complete switchers (ex-smokers) has inverted, from 2.5:1 in 2013-14, to 1.0:1 in 2018-19, and 0.6:1 in 2022-23.^2^ However, adult dual users still numbered up to 4.5 million in 2023.^1–3^ Dual use (DU), while no longer a predominant mode of EC use at the population level in the US, is still central to any account of the impact of EC use on individual and population health.

Some meta-analyses have reported no difference between DU and exclusive CC use for respiratory symptoms^4^ and cardiovascular disease,^5^ but were underpowered because many primary studies do not report DU separately from exclusive CC use and are therefore excluded. A recent more comprehensive meta-analysis (Glantz and Oliveira da Silva, 2026)^6^ reported that, relative to exclusive CC use, DU was associated with 21–42% increased risk of asthma, metabolic dysfunction, cardiovascular disease, stroke, COPD, and oral disease. This meta-analysis used imputation to nearly double its data set: where a primary study did not report the odds of disease for DU relative to CC use, the published EC odds ratio was substituted in its place (58 of 125 entries were imputed rather than measured).^6–8^ Substitution was rationalized on the basis that most of the 58 underlying studies used multivariate regression models, which treat EC and CC use as separate independent risk factors and therefore implicitly model their effects as multiplicative in dual use.

### Multivariate models assume dual-use risk; stratified models measure it

Following Glantz and colleagues, we call a source model “multivariate” when it enters EC and CC use as two separate yes/no indicators, so that dual use is both indicators set to yes, and “stratified” when respondents are classified into mutually exclusive groups (exclusive EC, exclusive CC, dual and non-use).^7^ Figure 1 contrasts the two modeling approaches. A multivariate model returns one average association for each product across all of its use patterns: the EC term pools exclusive and dual users, and the CC term pools exclusive smokers and dual users. Because the model adds the two terms on the log-odds scale, the DU odds ratio is the product of the EC and CC odds ratios by construction (Figure 1A); the model assumes multiplicativity rather than testing it. In plain terms, the model has no separate slot for dual users: it assumes that vaping adds the same relative risk whether or not a person also smokes, unless an EC × CC interaction term is added. A stratified model gives dual use its own coefficient, so the DU-versus-CC contrast is estimated directly, without any assumption about whether EC and CC use interact (Figure 1B). Segmenting exposure into mutually exclusive groups is therefore a best practice for observational studies, particularly when they do not test for an interaction between EC and CC use.^8^

**Figure 1.**
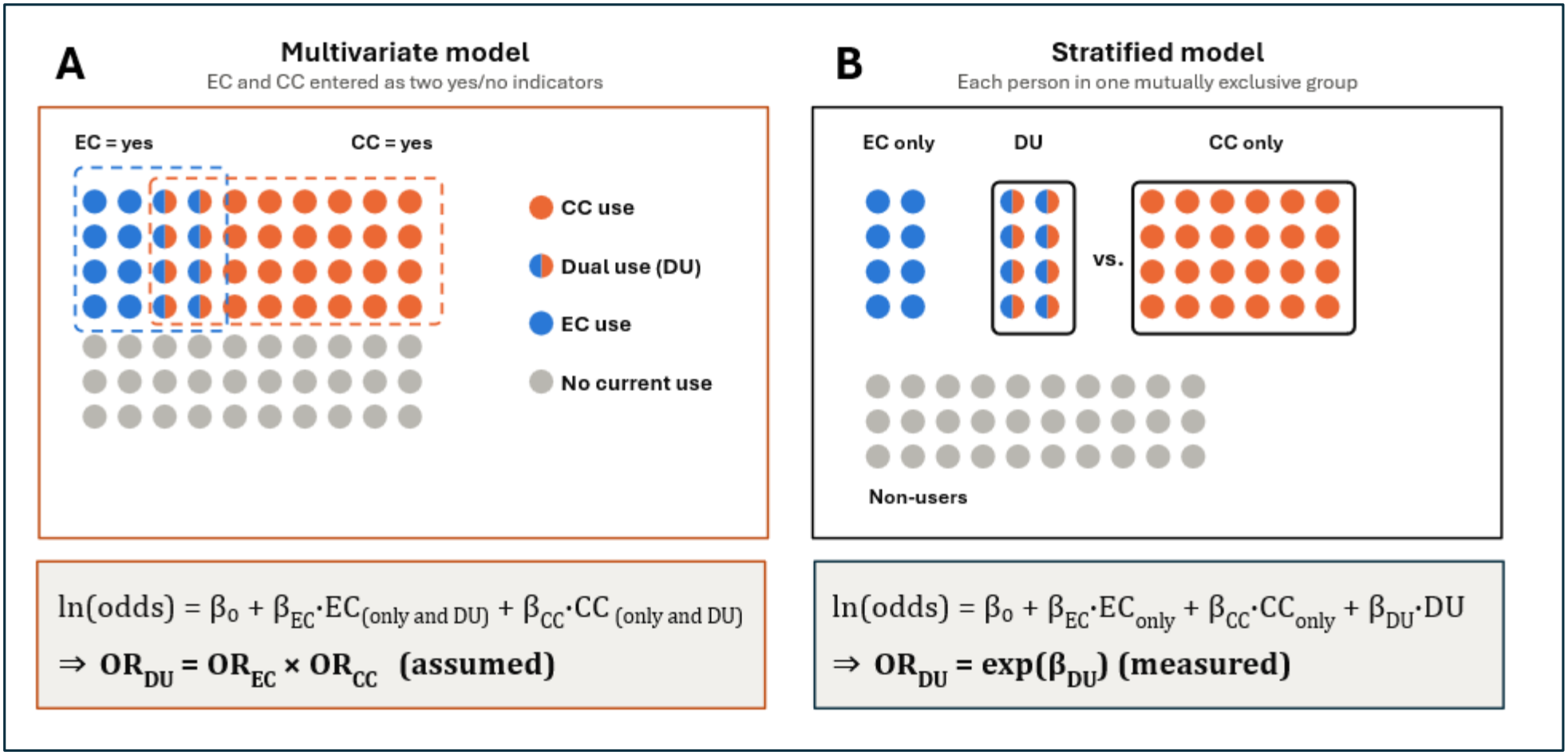
Multivariate and segmented (“stratified”) models of the same population (illustrative counts). Orange, current cigarette (CC) use; blue, current e-cigarette (EC) use; half orange and half blue, dual use (DU); grey, no current use. (A) A multivariate model enters EC and CC use as two yes/no indicators. Dual users fall in both sets, so each odds ratio averages exclusive and dual users, and the referent (“neither”) can include former users. Because the two terms add on the log-odds scale, the DU odds ratio equals the product of the EC and CC odds ratios by construction, so DU/CC equals the EC odds ratio. (B) A segmented model places each person in one mutually exclusive group and compares each group with never users, so DU has its own coefficient and DU/CC is estimated directly. A multivariate model with an EC × CC interaction term is equivalent.

Substituting the EC odds ratio for DU/CC is therefore valid only if the effects of EC and CC use multiply in dual users, and that condition can be tested wherever a study reports all three groups. We test it in the meta-analysis’s own data, asking how well the EC odds ratio predicts the DU-versus-CC odds ratio where both are measured. We then use the PATH Study to examine why it fails: dual use comprises two distinct patterns, daily and non-daily vaping, and adding EC displaces cigarette dose, chiefly in the daily mode, as a comparison with matched controls shows.

## 2. Data and methods

### Meta-analysis entries (Figure 2)

**Figure 2.**
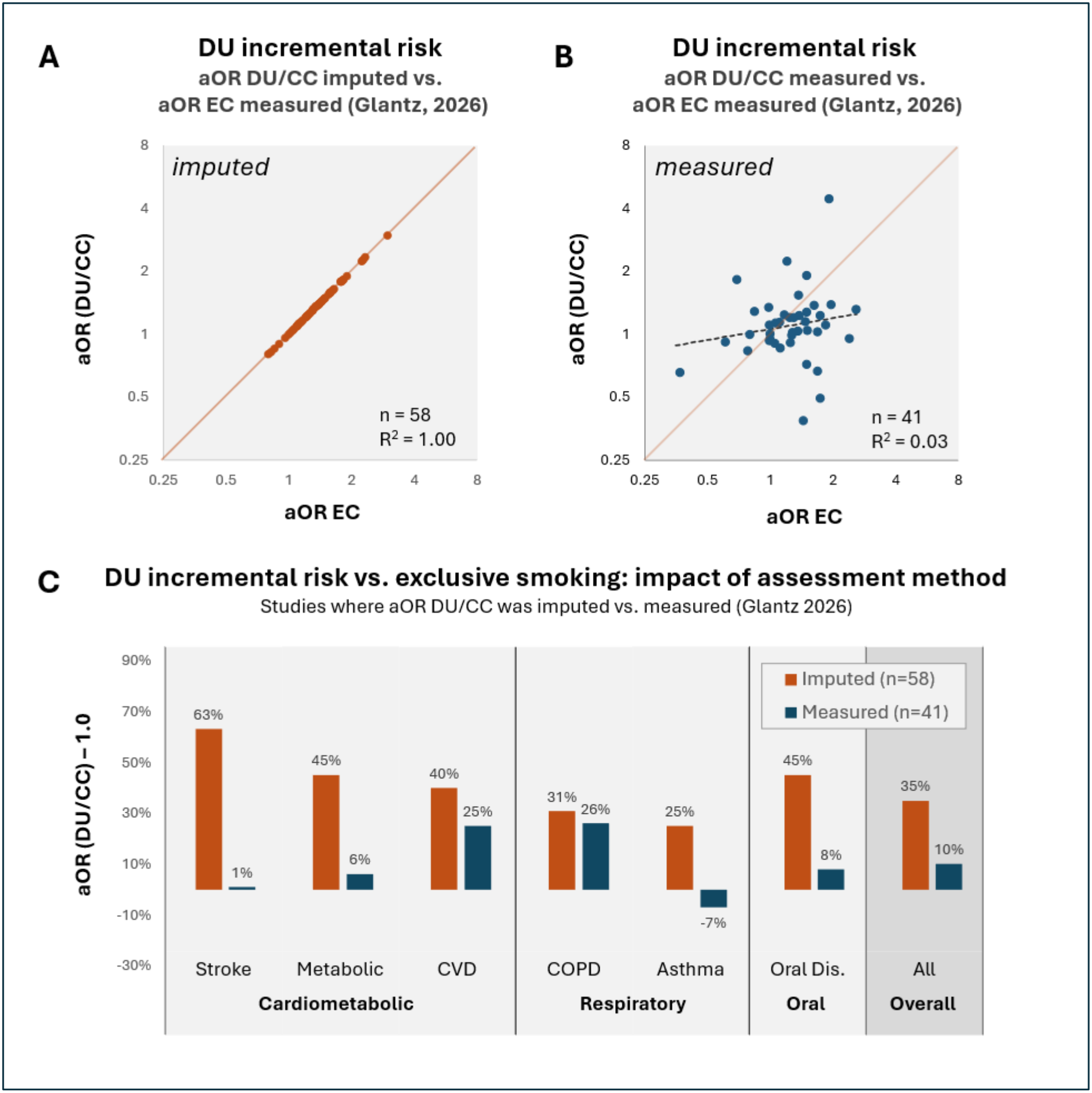
Dual-use versus cigarette odds ratio (DU/CC) against the e-cigarette (EC) odds ratio, imputed and measured, in the meta-analysis of Glantz and Oliveira da Silva. (A) The 58 entries in which the meta-analysis substituted the EC odds ratio for DU/CC; every point lies on the identity by construction. (B) The 41 entries reporting EC, CC and DU odds ratios against a common referent of non-use, with DU/CC calculated as OR(DU) ÷ OR(CC). Both axes are logarithmic, and the solid line is the identity, DU/CC = EC, which imputation assumes. The dotted line is a least-squares fit on the log scale (slope 0.17, 95% CI −0.17 to 0.52; R^2^ = 0.03). (C) Excess odds of dual use over exclusive smoking, DU/CC − 1, by disease area: geometric means across the 58 imputed entries (orange) and the 41 measured entries (blue). The imputed excess is 3.5 times the measured excess when comparing multivariate vs. stratified studies in the meta-analytic data set.

Entries were assembled from the source characteristics table and the published figures of the meta-analysis.^6^ The 125 entries fall into three groups. In 41, a stratified analysis reports odds ratios for EC use, CC use and DU against a common referent of non-use, so DU/CC can be calculated directly as OR(DU) ÷ OR(CC). In 58, the meta-analysis imputed DU/CC by substituting the EC odds ratio. The remaining 26 carry a DU-versus-CC estimate reported in or derived from the source study but lack the three odds ratios needed for the test; in four of them, the value carried appears to be the DU-versus-non-use odds ratio, entered in error (Appendix 2, Table A2.7). We also classified each entry’s source study as multivariate, stratified, both, or an EC-only contrast with no CC or DU arm, carrying over the coding of the earlier iteration of the meta-analysis^7^ and checking the 18 entries not coded there directly (Appendix 2, Section A2.4).

### Analysis (Figure 2)

The primary analysis asks how well the EC odds ratio predicts the measured DU/CC in the 41 stratified entries. We plotted one against the other on log axes, with the identity line that imputation assumes and a least-squares fit (Figure 2B). Because the claim concerns the increment from adding EC to smoking, we then compared excess odds (DU/CC minus 1.0): the excess imputation would have assigned to the 41 entries against the excess measured in them, and the excess carried by the 58 imputed entries against the same measured excess, overall and by disease area (Figure 2C). Summaries across entries are geometric means, the average on the log-odds scale on which the source models were fitted. As a secondary check, we pooled by inverse variance the log of each entry’s ratio of observed DU odds to the product of the EC and CC odds ratios, reporting I^2^ and Q; this ratio is measured DU/CC divided by the EC odds ratio, the vertical distance of each point from the identity in Figure 2B (Appendix 2, Section A2.6.4). ^9^

### Cohort data on EC and CC use intensity

We used the Population Assessment of Tobacco and Health Study (PATH), Waves 5 to 8, in the 18,810 adults observed at all four waves.^10^ Every-day smoking is taken from the survey item at each wave. Cigarette dose is cigarettes per calendar day for every-day smokers; for some-day smokers the public-use files give cigarettes per smoking day, an upper bound on calendar-day consumption, so we estimate displacement among every-day smokers at baseline and treat the estimate as conservative. Displacement is estimated as a between-group contrast at follow-up among adults who were exclusive smokers at the two preceding waves, conditioning on pre-exposure consumption. These estimates are unweighted. Vaping frequency (Figure 3) is described in adults who were current established smokers and used e-cigarettes every day or some days at Wave 6, 7 or 8, pooled across waves, with confidence intervals from a bootstrap resampling participants (Appendix 1, Sections A1.3 and A1.4).

**Figure 3.**
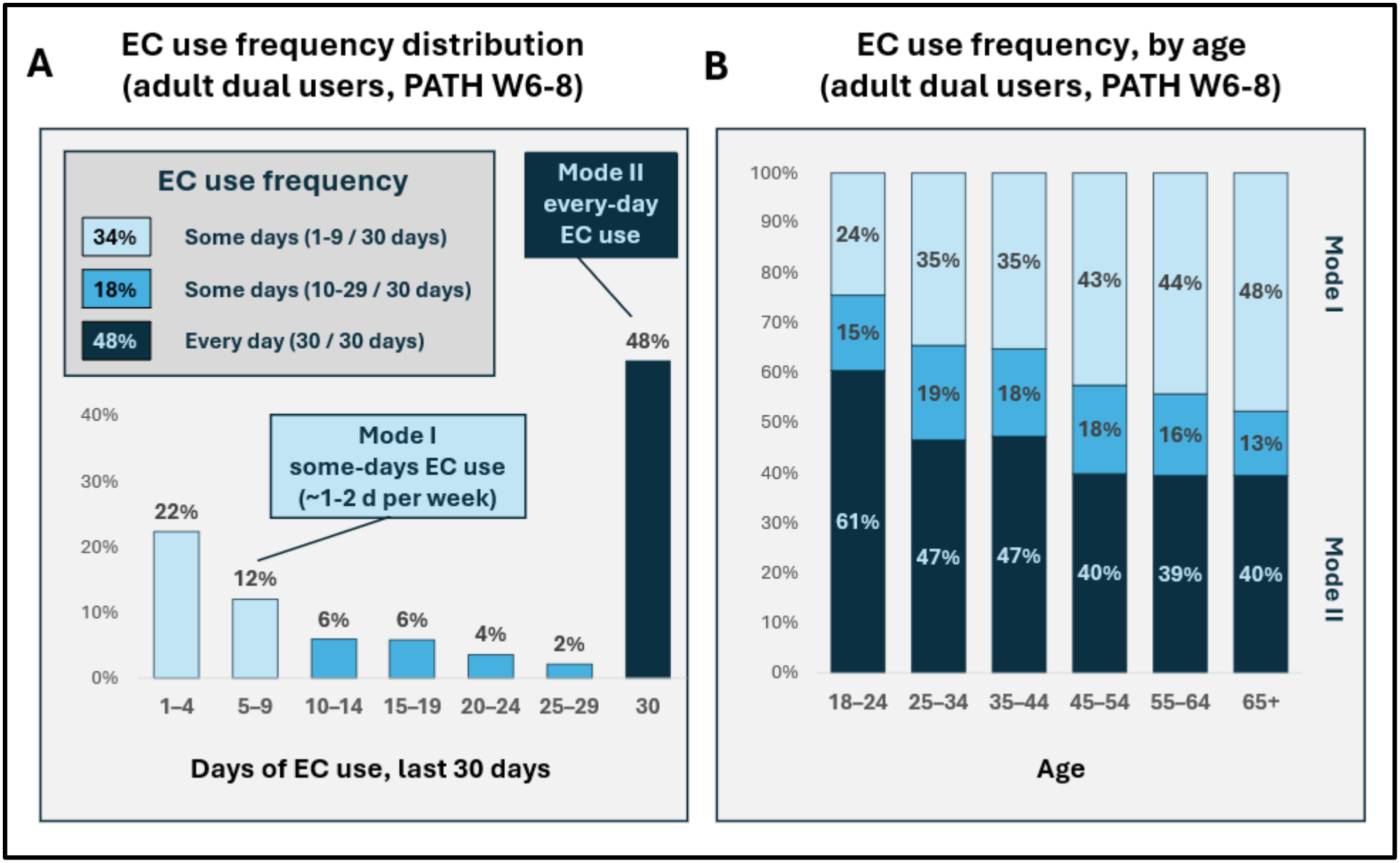
Days of e-cigarette use in the past 30 days among adult dual users, PATH Waves 6 to 8 pooled (3,094 observations from 2,332 adults): (A) all ages; (B) by age group. Shading distinguishes use on 1 to 9 days (34%), 10 to 29 days (17%) and all 30 days (48%). Mode I is non-daily use, concentrated at the low end; Mode II is daily use.

### Matched comparison of cigarette consumption after starting to vape (Figure 4)

**Figure 4.**
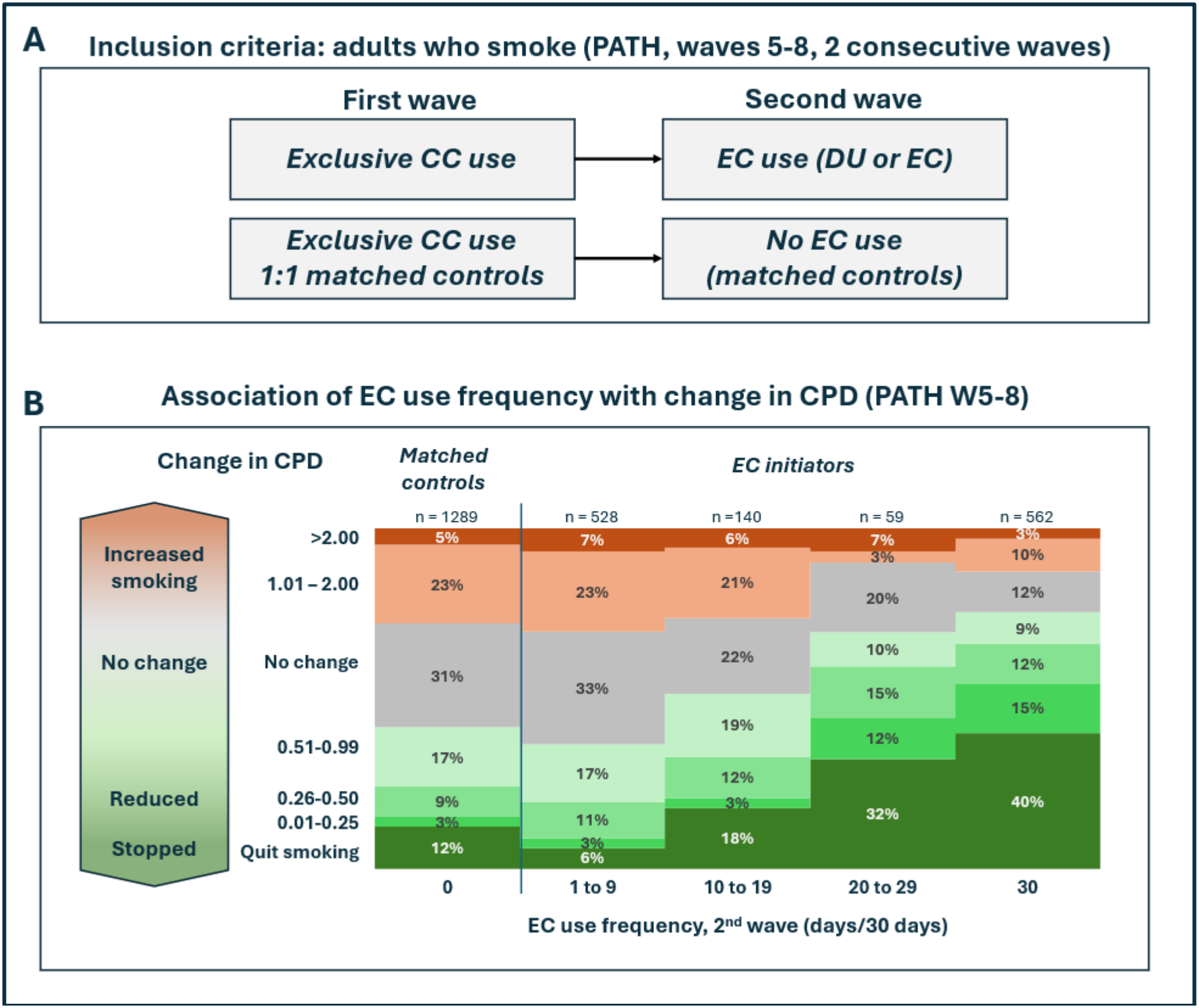
Change in cigarettes per day (CPD) after beginning to vape, by days of e-cigarette use, against matched controls; PATH Waves 5 to 8, pooled consecutive-wave transitions. (A) Inclusion: adults who smoked exclusively at the first wave, classified at the second wave by whether they had begun e-cigarette use (dual or exclusive use). (B) Ratio of second-wave to first-wave CPD by days of e-cigarette use in the past 30 days at the second wave; quit is no past-30-day cigarette use. Controls who did not begin vaping are matched to those who did on wave, age group, sex, every-day or some-day smoking and baseline CPD, and weighted to the initiators’ distribution (1,289 initiators: 1 to 9 days, n = 528; 10 to 19 days, n = 140; 20 to 29 days, n = 59; 30 days, n = 562; 8,629 controls).

We linked consecutive PATH waves (Waves 5 to 6, 6 to 7 and 7 to 8) on the participant identifier and pooled the three transitions. At the first wave of each pair we included adults who were current established smokers, had smoked in the past 30 days, had not used e-cigarettes or other e-products in the past 30 days, and reported 1 to 100 cigarettes per day (per day for every-day smokers; per smoking day for some-day smokers). At the second wave, adults reporting past-30-day e-cigarette use were classified by days of use (1 to 9, 10 to 19, 20 to 29, or 30 days); those reporting none formed the control pool. The outcome was the ratio of second-wave to first-wave cigarettes per day, grouped into six bands from more than doubled to reduced by over 75%, with quitting (no past-30-day cigarette use) as a seventh. Adults who began vaping were younger than those who did not (51% against 23% aged 18 to 34), so we matched the control pool to them by coarsened exact matching on wave pair, age group (six categories), sex, every-day or some-day smoking, and baseline cigarettes per day (1 to 5, 6 to 10, 11 to 19, 20 or more). Each control was weighted by the ratio of initiators to controls in its matching cell, so that the control group has the initiators’ distribution of these characteristics. Of 1,296 initiators, 1,289 had at least one control in their cell, and 8,629 of 9,512 potential controls contributed (effective sample size 4,450). After matching, standardised mean differences were below 0.01 for every matched variable, against 0.80 for age group before matching; race was not matched and remained imbalanced (0.19 for Black race). These estimates are unweighted for survey design (see also Appendix 1, Section A1.4.2).^11^

## 3 Results

### Study designs of meta-analytic data set

Of the 125 odds ratio (OR) entries included in the meta-analysis, 41% come from studies using only a multivariate model, 44% from studies using only a stratified analysis, 14% from studies reporting both, and 2% from studies comparing vapers with never-users, with no CC or DU arm (Appendix 2, Table A2.3).

### Imputed values do not predict measured values: odds ratios do not multiply

#### Imputed studies

In the 58 imputed entries, DU/CC was not measured, most often because the source study used a multivariate model, and the meta-analysis substituted the EC odds ratio with its confidence interval. Plotted against the EC odds ratio, every imputed value therefore lies on the identity line by construction (Figure 2A; Appendix 2, Table A2.2).

#### Stratified studies

The 41 stratified entries provide an internal control, because there the measured DU/CC can be tested against the value imputation would have assigned. The EC odds ratio is a poor predictor of the measured value (Figure 2B): the points scatter widely about the identity line (r = 0.16; R^2^ = 0.03), and the fitted slope on the log scale is 0.17 (95% CI −0.17 to 0.52) against the slope of 1.00 that imputation assumes.

#### Imputation vs. measurement

An odds ratio of 1.0 indicates background risk; only the part above 1.0 is the increment associated with exposure, and for DU/CC it is the increment from adding EC to smoking. Across the 41 entries, measured DU/CC averages 1.10, an excess of 10%, whereas imputation would have assigned 1.25, an excess of 25% (geometric means). Imputation therefore overstates the increment from adding EC to smoking 2.4-fold. The inverse-variance pooled ratio of observed DU odds to the product of the EC and CC odds ratios corroborates the shortfall (0.89, 95% CI 0.82 to 0.97). Because that ratio is expressed on the full odds scale, which includes the background of 1.0, the same shortfall looks smaller there (11%) than on the increment (Appendix 2, Section A2.6.4).

Figure 2C shows the excess by disease area. Across the 58 imputed entries the geometric mean DU/CC is 1.35, an excess of 35%, 3.5 times the 10% measured in the 41 stratified entries. Within the 41, using paired comparisons, imputation overstates the measured excess in six of eight disease areas, and in asthma it reverses the direction (Appendix 2, Section A2.6.3).

Within the stratified studies, dual use still carries modestly higher odds than exclusive smoking (geometric mean 1.10). This estimate comes from studies that rarely measure the duration or intensity of exposure.^8^ Few source studies measured intensity or duration of use of either EC or CC, which limited their precision. In the earlier iteration of the meta-analysis, only 39 of 124 odds ratios accounted for former smoking, only 6 adjusted for smoking duration or pack-years, and 69 used non-current use as the referent;^7^ in the present set, only 5 entries (4%) report DU separately for daily and non-daily EC use.^6^ Moreover, as shown next, it is a single mean for a behavior that is bimodal (daily versus infrequent EC use), and so describes neither mode well.

### “Dual use” names two use patterns: infrequent vs. daily EC use

Dual use is often described, both qualitatively and quantitatively, as a single exposure pattern.^6,7,12^ However, it comprises at least two distinct modes: non-daily use, typically on fewer than 10 days per month, and daily EC use.^13,14^

Among adult dual users at PATH Waves 6 to 8 (3,094 observations from 2,332 adults), days vaped in the past 30 were bimodal (Hartigan’s dip test P < .001): 48% (95% CI 46% to 50%) vaped on all 30 days, and most of the remainder on fewer than 10 days (34% of dual users; Figure 3A). The daily share fell with age, from 61% of dual users aged 18 to 24 to 47% at 25 to 44 and 39% to 40% from 45 onward (Figure 3B; odds ratio per decade of age 0.83, 95% CI 0.78 to 0.88).

### The daily mode displaces cigarette dose

Among adults who were exclusive every-day smokers at Waves 6 and 7, those who had begun vaping by Wave 8 were consuming at least 24% less than those who had not, conditioning on pre-exposure consumption (ratio 0.76, 95% CI 0.67 to 0.85; n = 1,782 still smoking, of whom 229 initiated). The reduction was confined to those vaping 20 or more days per month (0.51, 0.42 to 0.63, against 0.99, 0.88 to 1.12, for those vaping less often).

Those who began vaping were younger, so we next compared them with controls matched on age, sex, smoking frequency, baseline consumption and wave (Figure 4A; balance and outcome tables in Appendix 1, Section A1.4.2). Against matched controls, of whom 12% had quit and 24% had quit or at least halved their consumption, those vaping 1 to 9 days per month did no better (6% and 20%), those vaping 10 to 19 days somewhat better (18% and 33%), and those vaping 20 or more days much better: 32% and 59% at 20 to 29 days, and 40% and 66% among daily vapers (Figure 4B). Increases in consumption followed the same divide: 28% of controls and 30% of those vaping 1 to 9 days smoked more CPD in the second wave, against 10% to 13% of those vaping 20 or more days.

Restricted to exclusive every-day smokers who were still smoking at follow-up, 45% of those vaping 20 or more days per month had at least halved their cigarettes per day, against 13% of those vaping less often and 13% of matched controls (Appendix 1, Section A1.4.2). Displacement of this kind predicts the direction of the shortfall found above: if adding EC lowers cigarette dose, DU odds fall below the product of the EC and CC odds ratios. These data cannot establish its size, which depends on how disease risk responds over time to reduced consumption (see Limitations).

## 4. Discussion

We provide evidence that, within dual use, the effects of EC and CC are not multiplicative, and that dual use is better described as two distinct modes than as a unitary behavior characterized by a single mean. In a meta-analytic data set assembled to represent the field, imputation overstates the excess odds of dual use over smoking 2.4-fold. In PATH, dual use is bimodal: daily EC use is associated with substantial reduction in smoking, while infrequent use is not.^15,16^

The source multivariate models estimate an average EC effect across exclusive vapers and dual users, constrained to be the same whether or not the person smokes; they do not measure the effect of EC use among smokers separately. The imputed DU/CC values therefore restate the EC estimate by construction rather than adding independent evidence about dual users, and the same coefficients enter the meta-analysis’s comparison of EC users with non-users as well.

Carrying their confidence intervals over to the imputed entries compounds the error. Confidence intervals narrow as samples grow, and the EC estimate draws on exclusive vapers as well as dual users, so its interval is narrower than a direct DU/CC estimate would be. Because meta-analytic weights are inversely proportional to variance, the imputed entries were also over-weighted. In an illustrative study in which dual users are 30% of vapers, the imputed interval is 37% narrower and receives 2.6 times the weight of a direct estimate (Appendix 1, Section A1.2; Appendix 2, Section A2.5).

Appendix 2 documents further issues. The meta-analysis’s primary conclusion, that EC use “is associated with disease outcomes indistinguishable from or approaching cigarette use,” penalizes EC for failing to reverse background risk unrelated to tobacco and obscures the 52% to 76% lower tobacco-attributable risk for EC than CC use in its own estimates. Four entries carry DU-versus-non-use odds ratios in place of DU/CC, and several DU/CC values come from studies with no dual users (Appendix 2, Sections A2.1.3, A2.5 and A2.7).

Future observational studies could make imputation unnecessary by reporting dual use as a distinct exposure group, with the distribution of cigarette consumption and vaping frequency within it, and, where sample size permits, segmenting by cigarette dose. Testing EC × CC interactions directly, and following disease risk over time in dual users compared with quitters and continuing smokers matched on smoking history, would address what the present evidence cannot.

Distinguishing the impact of daily from non-daily EC use within dual use is a central open question.^8^ Pharmaceutical nicotine replacement offers a precedent: it also works by displacing cigarette nicotine, and its efficacy depends on adequate dose and adherence.^17^ Its labeling recommends daily use, multiple times per day (for example, “at least 9 Nicorette Lozenges daily”).^18^ If e-cigarettes are authorized as modified-risk products, comparable guidance on daily use may be warranted.

## 5. Limitations

Our reanalysis of the meta-analysis inherits the limitations of its primary studies, in how they define cohorts, characterize exposure and select outcomes, three domains into which the ROBINS framework groups sources of bias.^8,19^ Samples labelled EC users often include people who formerly or currently smoke, and by the meta-analysis’s own accounting only 32% of odds ratios controlled for former smoking in any form;^6^ exposure is mostly a binary or three-level indicator,^5,20^ and several entries rest on few events.^21^ The 41 three-arm entries may not represent the rest, and because most do not record vaping frequency, the measured value cannot be separated into daily and non-daily dual use.

The PATH analyses are observational. Matched controls are balanced on age, sex, smoking frequency, baseline consumption and wave, but not on unmeasured factors such as motivation to quit, and taking up vaping may itself mark a quit attempt. The results therefore describe what happens to smokers who begin vaping, not the effect of vaping alone. Perceptions of the relative risk of EC and CC also influence switching and are beyond the scope of this analysis.^22^ Cigarettes per day is a self-reported proxy for exposure, which may overstate the fall if smokers compensate. The estimates are unweighted, quitting is measured at a single follow-up wave, and one inter-wave interval spans the COVID-19 pandemic. The analysis shows that the dose condition for multiplicativity fails; it does not measure by how much disease risk changes as a function of intensity and duration of EC use.

## Author Contributions

Both authors contributed to conceptualization, methodology, and analysis. G.C. generated the figures. Both authors contributed to writing, review, and editing.

## Data Availability

The odds ratios analyzed here were extracted from the published figures and supplementary tables of the meta-analysis under examination and are listed entry by entry in Appendix 2 (Tables A2.2 and A2.5). PATH Study public-use files are available from the National Addiction and HIV Data Archive Program at https://www.icpsr.umich.edu/web/NAHDAP/studies/36498.

## Use of Artificial Intelligence

The authors used Claude (Anthropic; Opus 5.5, accessed Nov-Dec 2026) as an analytical assistant and for text restructuring. Under the authors’ direction, Claude wrote and ran code to perform initial calculations on publicly available data: the PATH Study public-use files, and the odds ratios published in the figures and supplementary tables of the meta-analysis under examination. All reported results were independently recalculated in Excel or Stata, and extracted values were checked against the original publications. All figures were produced by the authors by hand in PowerPoint and Excel; no AI tool was used to generate images. The authors reviewed all AI-assisted output and take full responsibility for the accuracy, integrity and content of the manuscript.

