## Supplement I for "Do e-cigarette and cigarette risks multiply? Evidence against multiplicativity and the limits of imputing dual-use risk in multivariate observational studies"

### Appendix 1. Methods and additional results: dual use, cigarette dose and how dual-use risk is estimated

**Do e-cigarette and cigarette risks multiply? Evidence against multiplicativity and the limits of imputing dual-use risk in non-randomized observational studies**


Gal Cohen, Steven Cook


#### A1.1 Scope of this appendix

This appendix documents the methods and additional results that do not depend on the meta-analysis examined in the main text: why a multivariate model cannot estimate a dual-use (DU) versus combusted-cigarette (CC) odds ratio or its confidence interval (Section A1.2), the two modes of dual use (Section A1.3) and the displacement of cigarette dose after smokers begin vaping, including the matched comparison (Section A1.4). Everything specific to the meta-analysis by Glantz and Oliveira da Silva (2026)[1], including the reanalysis of its 125 entries and the entry-by-entry findings, is in Appendix 2.

Abbreviations: CC, combusted cigarette; EC, e-cigarette; DU, dual use of EC and CC; CPD, cigarettes per day; OR, odds ratio; CI, confidence interval; PATH, Population Assessment of Tobacco and Health Study; SMD, standardised mean difference.

#### A1.2 What a multivariate model estimates for dual use, and with what precision

##### A1.2.1 The algebra

As shown in main-text Figure 1, a multivariate model enters EC and CC use as two yes/no indicators, and a stratified model classifies respondents into mutually exclusive groups (exclusive EC, exclusive CC, dual use and non-use).

*Multivariate models*

In the multivariate model:

$\ln(\text{odds}) = \beta_0 + \beta_{EC} \cdot EC + \beta_{CC} \cdot CC$,

the DU odds ratio is $\exp(\beta_{EC} + \beta_{CC})$, and

the CC odds ratio is $\exp(\beta_{CC})$, so

$DU/CC = \exp(\beta_{EC} + \beta_{CC}) \div \exp(\beta_{CC}) = \exp(\beta_{EC}) = OR_{EC}$.

In plain terms, the model has no separate slot for dual users. It assumes that vaping adds the same relative risk whether or not a person also smokes, so “dual users compared with smokers” and “vapers compared with non-users” become the same number. Using that number as a dual-use estimate assumes multiplicativity rather than testing it.

Two consequences follow, one for the point estimate and one for its confidence interval:

1. The EC coefficient pools two contrasts and forces them to share one value, so an imputed DU/CC is accurate only if the two are equal:

   a. OR of exclusive EC users relative to non-use

   b. OR of dual users relative to exclusive smoking

2. The confidence interval of the EC coefficient is narrower than that of a directly measured DU/CC, because it draws on both contrasts rather than the second alone (Section A1.2.2).

*Stratified models (and multivariate models with an interaction term between EC and CC)*

When an EC × CC interaction term is included, or a stratified model is used, DU gains its own parameter, and DU/CC is estimated directly as $OR_{DU} \div OR_{CC}$. Neither consequence then applies: DU/CC rests on the dual users actually observed, so its interval is wider than the imputed one, and correct.

##### A1.2.2 Consequence for the confidence interval: an illustration

Table A1.1 illustrates the effect of imputation on the confidence interval in a hypothetical study of 10,000 adults in which dual users are 10% of smokers and 30% of vapers, and the OR is 1.3 for EC use and 2.0 for CC use.

<u>The key point is that a confidence interval narrows as the sample grows.</u> For a log odds ratio, each group in the comparison contributes a variance term that depends on its size, n, and the proportion with the outcome, p:

$$\text{Var}(\ln OR) \approx 1 / [n_1 \cdot p_1(1 - p_1)] + 1 / [n_0 \cdot p_0(1 - p_0)]$$

With similar outcome rates, the variance therefore scales as $1/n$, and the smallest group dominates. The standard error, and with it the width of the confidence interval on the log scale, scales as $1/\sqrt{n}$.

*Direct estimate (stratified model).* DU/CC rests on the 200 dual users (the 1,800 exclusive smokers add little), so its variance scales as 1/200.

*Imputed estimate (multivariate model).* The EC coefficient adds the 467 exclusive vapers (the 7,533 non-users again add little), so its variance scales as roughly $1/(200 + 467) = 1/667$, about a third as large.

*Result.* Allowing for the different outcome rates in each group, the exact ratio of the two variances is 2.6 (0.0325 against 0.0127). The imputed entry therefore receives 2.6 times the weight in an inverse-variance meta-analysis, and its standard error is $1/\sqrt{2.6} = 0.63$ times as large (0.113 against 0.180), so its interval is 37% narrower.

The imputed entry gains this weight even though 61% of the estimate reflects vaping among non-smokers. The fewer the dual users relative to exclusive vapers, the larger that share, and the greater the discordance between imputation and direct measurement.

**Table A1.1. Dual-use versus cigarette odds ratio (DU/CC) estimated directly and imputed from a multivariate model, in an illustrative study**

| | Direct (stratified) | Imputed (multivariate) |
| --- | --- | --- |
| Contrasts used | DU vs exclusive CC | DU vs exclusive CC, pooled with exclusive EC vs non-use |
| Share of estimate from DU vs exclusive CC | 100% | 39% |
| Standard error of ln DU/CC | 0.180 | 0.113 |
| 95% CI, as a multiple of the estimate | ×/÷ 1.42 | ×/÷ 1.25 |
| Relative weight in an inverse-variance meta-analysis | 1.0 | 2.6 |
| Term for a difference between the two contrasts | Not needed (estimated directly) | None |

*Illustrative study of 10,000 adults: 1,800 exclusive smokers, 200 dual users, 467 exclusive vapers and 7,533 non-users; baseline risk 10%, EC odds ratio 1.3, CC odds ratio 2.0. Standard errors use the large-sample variance of a log odds ratio; the multivariate EC coefficient is approximated as the precision-weighted pool of the two contrasts.*

#### A1.3 Two modes of dual use (main-text Figure 3)

*Sample.* Adults who were current established cigarette smokers and used e-cigarettes every day or some days at PATH Wave 6, 7 or 8, pooled across waves (3,094 observations from 2,332 adults).[2] Confidence intervals resample participants (bootstrap), because adults observed at more than one wave contribute more than one observation.

*Distribution.* Days of e-cigarette use in the past 30 days were bimodal (Hartigan’s dip test, $D = 0.115$, $P < .001$): 48% (95% CI 46% to 50%) vaped on all 30 days, and most of the remainder on fewer than 10 days (Table A1.2). The daily share fell with age (odds ratio per decade 0.83, 95% CI 0.78 to 0.88; Table A1.3).[3]

**Table A1.2. Days of e-cigarette use in the past 30 days among dual users (main-text Figure 3A)**

| Days | 1–4 | 5–9 | 10–14 | 15–19 | 20–24 | 25–29 | 30 |
| --- | --- | --- | --- | --- | --- | --- | --- |
| % of dual users | 22 | 12 | 6 | 6 | 4 | 2 | 48 |

**Table A1.3. Days of e-cigarette use by age group (main-text Figure 3B, % of dual users in each age group)**

| Age | 1–9 days | 10–29 days | 30 days |
| --- | --- | --- | --- |
| 18–24 | 21 | 18 | 61 |
| 25–34 | 31 | 22 | 47 |
| 35–44 | 33 | 20 | 47 |
| 45–54 | 41 | 19 | 40 |
| 55–64 | 39 | 21 | 39 |
| 65+ | 44 | 16 | 40 |

### A1.4 Displacement of cigarette dose (main-text Figure 4)

#### A1.4.1 Displacement among adults who began vaping

*Sample and estimate.* Adults observed at all four PATH waves (5 to 8; n = 18,810) who smoked every day and used no e-cigarettes or other e-products in the past 30 days at both Wave 6 and Wave 7 (n = 1,991). Initiation is past-30-day e-product use at Wave 8 (286 initiators). The outcome is log cigarettes per day at Wave 8 among those still smoking (n = 1,782; 229 initiators). Excluded were 145 who had stopped smoking, for whom cigarettes per day is undefined (so the estimate understates total displacement), and 64 with no usable consumption at Wave 8 (7 initiators). Ordinary least squares with robust standard errors, conditioning on log consumption at Wave 7, gives a ratio of 0.76 (95% CI 0.67 to 0.85) for initiators against non-initiators (Table A1.4). This is an upper bound on the calendar-day ratio: anyone who had moved to some-day smoking is assigned cigarettes per smoking day, which overstates their calendar-day consumption.

**Table A1.4. Displacement of cigarette consumption after beginning to vape (ratio of cigarettes per day at follow-up, initiators against non-initiators)**

| Specification | n smoking at follow-up (initiators) | Ratio (95% CI) |
| --- | --- | --- |
| Primary: every-day smokers at Waves 6 and 7, outcome Wave 8 | 1,782 (229) | 0.76 (0.67–0.85) |
| Vaping 20+ days per month at Wave 8 | 1,639 (86) | 0.51 (0.42–0.63) |
| Vaping 1 to 19 days per month at Wave 8 | 1,643 (90) | 0.99 (0.88–1.12) |

The two frequency rows come from one model comparing each initiator group with the same 1,553 non-initiators; 53 initiators with no days of e-cigarette use recorded (other e-products only, or missing) are excluded from it.

#### A1.4.2 Matched comparison of smokers who did and did not begin vaping

*Data.* PATH public-use adult files, Waves 5 to 8.[2] Consecutive waves were linked on the participant identifier (Wave 5 to 6, 6 to 7 and 7 to 8) and the three transitions pooled; sex agreed across linked waves in 99.9% of links. Missing-value codes were set to missing.

*First wave.* Adults who were current established smokers, had smoked in the past 30 days, had not used e-cigarettes or other e-products in the past 30 days, and reported 1 to 100 cigarettes per day. Cigarettes per day is the every-day item for every-day smokers and the number per smoking day for some-day smokers (see main-text Methods). Thirty-seven records reporting more than 100 cigarettes per day at baseline (maximum 6,620), almost certainly entry errors, were excluded.

*Second wave.* Adults reporting past-30-day e-cigarette use were classified by days of use (1 to 9, 10 to 19, 20 to 29, 30). Those reporting none formed the control pool. Quit is no past-30-day cigarette use; otherwise the outcome is the ratio of second-wave to first-wave cigarettes per day, grouped as above 2.00, 1.01 to 2.00, exactly 1, 0.51 to 0.99, 0.26 to 0.50 and 0.01 to 0.25.

*Matching.* Adults who began vaping were younger than those who did not (51% against 23% aged 18 to 34), and younger smokers change their smoking more readily. We matched the control pool to all initiators combined by coarsened exact matching on wave pair, age group (six categories), sex, every-day or some-day smoking, and baseline cigarettes per day (1 to 5, 6 to 10, 11 to 19, 20 or more), weighting each control by the ratio of initiators to controls in its cell.[4] Of 1,296 initiators, 1,289 had at least one control in their cell; 8,629 of

9,512 potential controls contributed (effective sample size 4,450). Matched variables are balanced exactly; race, which was not matched, remains imbalanced (Table A1.5). One control group is matched to all initiators rather than separately to each frequency group; the frequency groups are similar in age, sex and baseline smoking. Estimates are unweighted for survey design and describe the PATH sample.

**Table A1.5. Balance between initiators and controls before and after matching**

| Characteristic at first wave | All initiators | Matched controls | All controls, unmatched | SMD, matched | SMD, unmatched |
| --- | --- | --- | --- | --- | --- |
| Age 18–24 | 13.7% | 13.7% | 3.5% | 0.00 | 0.37 |
| Age 25–34 | 37.2% | 37.2% | 19.6% | 0.00 | 0.40 |
| Age 35–44 | 22.7% | 22.7% | 18.5% | 0.00 | 0.10 |
| Age 45–54 | 14.1% | 14.1% | 19.7% | 0.00 | -0.15 |
| Age 55–64 | 10.2% | 10.2% | 24.9% | 0.00 | -0.39 |
| Age 65+ | 2.1% | 2.1% | 13.7% | 0.00 | -0.44 |
| Female | 59.0% | 59.0% | 53.6% | 0.00 | 0.11 |
| Hispanic | 15.5% | 14.9% | 13.1% | 0.02 | 0.07 |
| White | 76.8% | 70.1% | 70.5% | 0.15 | 0.14 |
| Black | 13.4% | 20.4% | 21.4% | -0.19 | -0.21 |
| Other race | 9.8% | 9.5% | 8.1% | 0.01 | 0.06 |
| Every-day smoker | 79.9% | 79.9% | 82.7% | 0.00 | -0.07 |
| Cigarettes per day, mean | 11.9 | 11.9 | 13.2 | -0.00 | -0.14 |
| n (weighted n) | 1,289 | 8,629 (1,289) | 9,512 | | |

**Table A1.6. Change in cigarettes per day by days of e-cigarette use at the second wave (column %; main-text Figure 4B)**

| Ratio of follow-up to baseline CPD | All controls, unmatched | Matched controls | 1–9 days | 10–19 days | 20–29 days | 30 days |
| --- | --- | --- | --- | --- | --- | --- |
| >2.00 | 5.0 | 5.0 | 6.8 | 5.7 | 6.8 | 3.0 |
| 1.01–2.00 | 23.0 | 23.0 | 23.5 | 20.7 | 3.4 | 9.6 |
| No change | 32.1 | 30.6 | 33.1 | 22.1 | 20.3 | 12.1 |
| 0.51–0.99 | 17.8 | 17.4 | 17.0 | 18.6 | 10.2 | 9.3 |
| 0.26–0.50 | 8.6 | 8.6 | 10.6 | 12.1 | 15.3 | 11.6 |
| 0.01–0.25 | 3.3 | 3.2 | 2.8 | 2.9 | 11.9 | 14.6 |
| Quit | 10.3 | 12.3 | 6.1 | 17.9 | 32.2 | 39.9 |
| *Quit or at least halved* | 22.1 | 24.1 | 19.5 | 32.9 | 59.3 | 66.0 |
| *Any reduction, including quit* | 39.9 | 41.5 | 36.6 | 51.4 | 69.5 | 75.3 |
| *Increased* | 28.0 | 28.0 | 30.3 | 26.4 | 10.2 | 12.6 |
| n | 9,512 | 1,289 (weighted; 8,629 controls) | 528 | 140 | 59 | 562 |

*Restriction to every-day smokers.* Halving compares cigarettes per day at baseline and at the next wave among adults who smoked every day at baseline and were still smoking at follow-up. For those who had moved to some-day smoking at follow-up, consumption is taken per smoking day, which understates their reduction per calendar day. Overall, 45.3% (95% CI 40.0% to 50.7%; n = 331) of those vaping 20 or more days per month had at least halved their cigarettes per day, against 13.2% (10.5% to 16.5%; n = 499) of those vaping less often and 12.4% (11.7% to 13.2%; n = 7,349) of those who did not begin vaping, or 12.6% with the controls weighted to the initiators as above.
