## Supplement II for "Do e-cigarette and cigarette risks multiply? Evidence against multiplicativity and the limits of imputing dual-use risk in multivariate observational studies"

### Appendix 2. The meta-analysis of Glantz and Oliveira da Silva (2026): overview and supporting detail

**Do e-cigarette and cigarette risks multiply? Evidence against multiplicativity and the limits of imputing dual-use risk in multivariate observational studies**


Gal Cohen, Steven Cook


#### Part A. Overview

##### A2.1 Overview of concerns

This appendix provides a more extensive treatment of concerns with the meta-analysis of Glantz and Oliveira da Silva 2026.[1,2] The meta-analysis compares disease odds for EC use, CC use and DU. One concern previously raised about its earlier iteration (Glantz et al., 2024) was addressed: a stroke study with impossible sample sizes was retracted and removed in the 2026 meta-analysis, changing a brittle major result.[1,3–5] **Three substantive categories of concern remain, spanning errors and imprecisions (Table A2.1) and misleading framing.**[5]

Abbreviations: CC, combusted cigarette; EC, e-cigarette; DU, dual use of EC and CC; DU/CC, odds ratio for DU relative to exclusive CC use; OR, odds ratio; aOR, adjusted odds ratio; CI, confidence interval; CVD, cardiovascular disease; COPD, chronic obstructive pulmonary disease; MI, myocardial infarction; NHIS, National Health Interview Survey.

##### A2.1.1 Concern #1: imputation of the dual-use comparison (copying EC OR rather than measuring DU/CC OR)

Fifty-eight of the 125 entries in Figure 2 of the meta-analysis (46%) are not measurements. They are copies, made by a rule the meta-analysis’s supplement states: the odds ratio for EC use is carried over as the odds ratio for DU relative to CC, with the same point estimate and confidence interval appearing in both Figure 2 and Figure e2 (Section A2.3, Table A2.2). **The substitution is valid only if EC and CC do not modify each other’s effects, if both exposures and the covariates are correctly coded and estimated, and if dual users exist in the sample**.[5,6] None of these conditions is verified, and each fails in identifiable entries. The no-interaction assumption rests on a single non-significant interaction test in one study that was contradicted by a replication study, while other sources report a significant interaction (Section A2.5). In 26 of the 58 entries (45%), the meta-analysis’s own eTable e2 records no CC and no DU estimate, and three of these studies excluded people who smoke by design, so there was no dual use (Section A2.3).

Where the assumption can be tested in stratified studies, it fails. In the 41 entries that report all three odds ratios, imputation would overstate the excess odds of DU over CC use 2.4-fold (Section A2.6; main-text Figure 2). This is consistent with our earlier finding, using the prior meta-analysis as an internal control, that imputed DU/CC estimates exceeded reported values by up to fourfold.[5] Because the imputed entries also carry the confidence interval of an EC estimate drawn largely from vaping among non-smokers, rather than of a contrast within people who smoke, they are systematically over-weighted (Section A2.5; Appendix 1, Section A1.2). Four apparent transcription errors further inflate DU/CC values in Figure 2, and one entry uses values superseded by a published correction (Section A2.7).

**Table A2.1. Errors and concerns in the Figure 2 entries of the meta-analysis, by category**

| Category of error / concern in (Glantz 2026) Figure 2 | Number of entries | See section |
| --- | --- | --- |
| **Imputation**<br>**(EC OR substituted for OR DU/CC)** | 58 of 125 | A2.3, A2.4 |
| • **Insufficient sample to characterize DU** | | A2.3, A2.5 |
| ○ No CC and no DU OR, only EC OR | 26 of 58 | A2.3 |
| ○ No EC-CC dual-users in the sample or DU is not defined as EC-CC | 7 of 125 | A2.5 |
| • **EC-CC interaction exists or was not tested for** | | A2.5 |
| ○ EC-CC interaction reported and yet imputation was performed | 2 of 58 | A2.5 |
| ○ EC-CC interaction test performed incorrectly by primary authors; interaction reported in replication study | 1 of 58 | A2.5 |
| ○ EC-CC interaction not tested for | 55 of 58 | A2.5 |
| **Transcription error / version control** | 5 of 125 | A2.7 |
| ○ Stratified study, DU was used instead of DU/CC | 4 of 67 | A2.7 |
| ○ Multivariate study, EC was updated (Fig 2);<br>Also, Fig 1 cites data from wrong study | 1 of 58 | A2.7 |

##### A2.1.2 Concern #2: imprecise study-level exposure quantification

Exposure is imprecisely quantified throughout the source studies. Duration of smoking, time since cessation and duration of EC use are frequently unreported, which precludes dose–response assessment.[5] Within the cardiovascular entries alone, two studies report no significant association between CC use and cardiovascular disease (Gathright 2020, labelled 2019 in Figure 2: 0.92, 95% CI 0.75–1.13; El-Shahawy 2022: 1.05, 0.68–1.62), which raises basic concerns about confounding and outcome ascertainment. A newly added study (Alzahrani 2023) rests on 12 myocardial infarctions over eight years; the cases had a median age of 57, about twice the median age of 28 among the EC users, and a single linear age term cannot absorb age confounding of this magnitude (Section A2.8). These studies, together with the retracted stroke study, show that the meta-analysis’s quality rating could not support imputation broadly even if EC and CC effects did not interact.

##### A2.1.3 Concern #3: misleading framing of the headline metric

**The headline metric, a ratio of odds ratios comparing EC with CC use, understates the risk reduction associated with switching, because it penalises EC for failing to reverse background risk unrelated to tobacco and nicotine use.** An odds ratio of 1.0 is background; only the excess above 1.0 is associated with exposure. Figure A2.1 separates the two using the meta-analysis’s own estimates: EC users carry 52% to 76% lower tobacco-attributable risk than CC users across key disease areas. **The abstract’s framing, that EC use “is associated with disease outcomes indistinguishable from or approaching cigarette use”, obscures the actual magnitude of the risk reduction clearly evident in the data (see Figure A2.1).** This framing has already been cited in prominent journals as evidence that EC use offers no reduction in risk relative to CC use.[7–9] The consequences are substantial: analyses of PATH data estimate that, in the US alone, about half a million adults each year continue smoking who would otherwise have switched, because they perceive EC as no less harmful than CC; these include dual users who might otherwise have stopped smoking completely.[10]

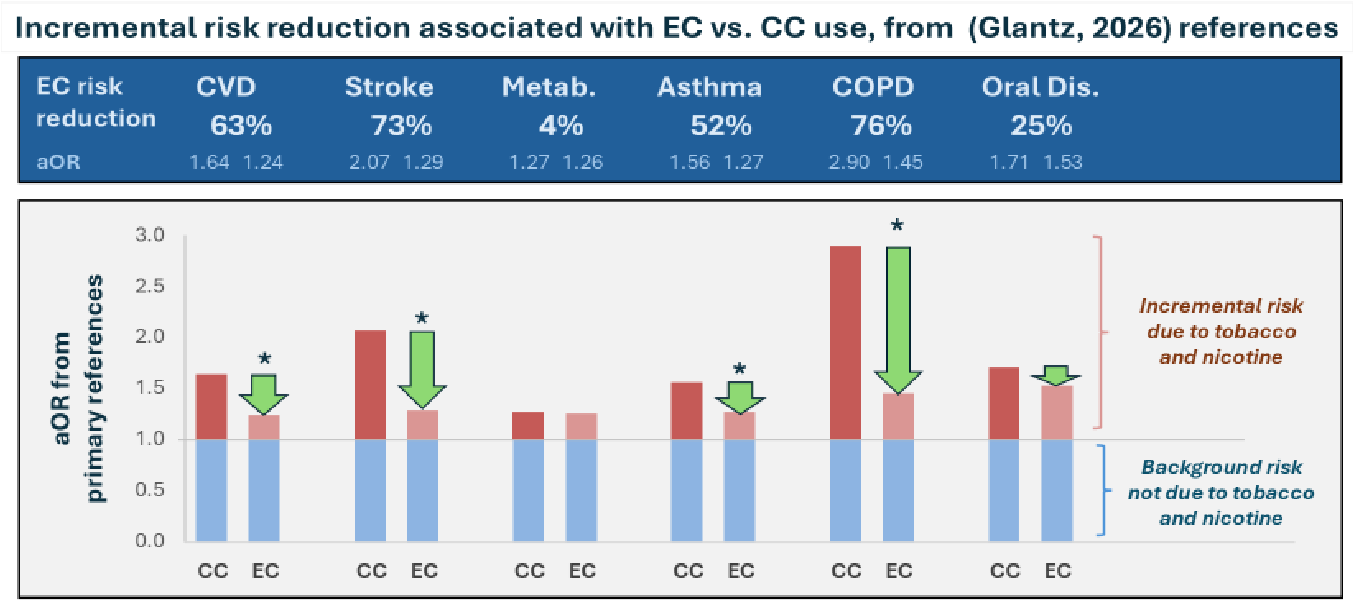


**Figure A2.1. Incremental risk reduction associated with EC versus CC use, from the meta-analysis’s estimates.** Blue bars, background risk not due to tobacco or nicotine use; red bars, incremental risk associated with tobacco and nicotine use; green bars, the reduction in tobacco- and nicotine-attributable risk for EC against CC use (percentage shown in the top panel). *Statistically significant differences in the overall aOR.

##### A2.2 Summary

EC use does carry real risk compared with non-use of any tobacco product; however, quantifying this risk precisely matters greatly for public health policy and outcomes. The 2026 revision of the meta-analysis missed an opportunity to improve its precision and accuracy, and its framing overstates what the data support. Part B documents each point.

#### Part B. Supporting detail

##### A2.3 The 58 entries in which the EC odds ratio was substituted for DU/CC

In 58 entries, the Figure 2 value (DU/CC) equals the Figure e2 value (EC versus non-use), with an identical confidence interval in all but one (Table A2.2). The meta-analysis itself reports that 60 of the 125 DU/CC odds ratios were based on stratified estimates and the remaining 65 were not.

What the meta-analysis records for these 58 entries shows is how little supports the substitution:

- In 26 (45%), its own Table e2 records no CC and no DU estimate, so the substituted value cannot be checked against anything.
- In 30 (52%), a CC odds ratio is recorded but no DU odds ratio.
- In 2 (3%), a DU odds ratio is recorded in Figure e3 (Kim T 2020b; Tran 2020), but the EC value was substituted regardless.

In 5 of the 58 (9%), the source study had no group of current EC-plus-CC dual users, so there was no DU/CC to estimate. Three studies excluded people who currently smoke by design (Lim 2024; Osei 2019b; Mohajeri 2023). One defined "dual" use as vaping both nicotine and cannabis (Sun 2024). One assigned each person a single tobacco product, with no dual-use category (Alamer 2024; Table A2.4).

##### Table A2.2. The 58 Figure 2 entries in which the EC odds ratio was substituted for DU/CC (Glantz, 2026)

| Area | Ref # | Study | Endpoint | **Fig 2 DU/CC (95% CI)** | **Fig e2 EC vs non-use (95% CI)** | Fig e4 CC vs non-use | Fig e3 DU vs non-use | Model* |
|---|---|---|---|---|---|---|---|---|
| CVD | 26 | Alzahrani (2018) | MI | **1.79 (1.20–2.67)** | **1.79 (1.20–2.67)** | 2.72 (2.29–3.24) | — | M |
| CVD | 58 | El-Shahawy (2022) | ED | **2.24 (1.42–3.54)** | **2.24 (1.42–3.54)** | 1.05 (0.68–1.62) | — | M |
| CVD | 60 | Farfán Bajaña (2024) | Composite (CHD, MI, stroke, CVD) | **1.09 (0.74–1.59)** | **1.09 (0.74–1.59)** | 1.54 (1.32–1.79) | — | M |
| CVD | 61 | Farsalinos (2019) | CHD | **1.31 (0.79–2.17)** | **1.31 (0.79–2.17)** | 1.73 (1.46–2.05) | — | M |
| CVD | 65 | Goldberg Scott (2023) | MI | **1.30 (0.66–2.56)** | **1.30 (0.66–2.56)** | — | — | M |
| CVD | 104 | Qeadan (2023) | Composite (CHD, MI, stroke, CVD) | **1.02 (0.89–1.17)** | **1.02 (0.89–1.17)** | — | — | M |
| Stroke | 42 | Bricknell (2021) | Stroke | **1.62 (1.16–2.27)** | **1.62 (1.16–2.27)** | 2.10 (1.87–2.36) | — | M |
| Stroke | 65 | Goldberg Scott (2023) | Stroke | **1.65 (0.94–2.89)** | **1.65 (0.94–2.89)** | — | — | M |
| Metabolic | 75 | Kim T (2020b) | Metab. | **1.40 (1.08–1.81)** | **1.40 (1.08–1.81)** | — | 1.13 (0.82–1.55) | M |
| Metabolic | 81 | Lim (2024) | Insulin res. | **1.38 (1.03–1.84)** | **1.38 (1.03–1.84)** | — | — | E |
| Metabolic | 114 | Sompa (2022) | Waist circ | **1.90 (1.03–3.50)** | **1.90 (1.03–3.50)** | — | — | M |
| Metabolic | 141 | Zhang (2022) | Prediabetes | **1.22 (1.09–1.36)** | **1.22 (1.09–1.36)** | — | — | B |
| Asthma | 33 | Bayly (2019) | Asthma | **0.90 (0.71–1.15)** | **0.90 (0.71–1.15)** | 1.92 (1.33–2.78) | — | M |
| Asthma | 35 | Bhatta (2020) | Asthma | **1.30 (0.79–2.13)** | **1.30 (0.79–2.13)** | 1.89 (1.15–3.10) | — | M |
| Asthma | 38 | Boyd (2021) | Wheezing/cough | **1.09 (0.78–1.53)** | **1.09 (0.78–1.53)** | 1.15 (0.76–1.74) | — | M |
| Asthma | 39 | Braymiller (2020) | Wheezing/cough | **0.85 (0.54–1.34)** | **0.85 (0.54–1.34)** | — | — | M |
| Asthma | 40 | Brose (2024) | Wheezing/cough | **1.49 (1.44–1.54)*** | **1.49 (1.37–1.62)** | — | — | B |
| Asthma | 41 | Brunette (2023) | Asthma | **1.12 (0.45–2.82)** | **1.12 (0.45–2.82)** | 0.99 (0.48–2.03) | — | M |
| Asthma | 44 | Chaffee (2021a) | Asthma | **1.36 (0.95–1.95)** | **1.36 (0.95–1.95)** | — | — | M |
| Asthma | 49 | Choi (2016) | Asthma | **1.78 (1.20–2.64)** | **1.78 (1.20–2.64)** | — | — | M |
| Asthma | 55 | Delmas (2024) | Bronchitis | **1.27 (1.19–1.36)** | **1.27 (1.19–1.36)** | — | — | B |
| Asthma | 74 | Kim (2017) | Asthma | **1.13 (1.01–1.26)** | **1.13 (1.01–1.26)** | 1.57 (1.39–1.78) | — | M |
| Asthma | 79 | Lee SY (2023) | Asthma | **1.22 (1.04–1.43)** | **1.22 (1.04–1.43)** | 1.15 (1.05–1.26) | — | B |
| Asthma | 87 | McConnell (2017) | Wheezing/cough | **1.24 (0.78–1.98)** | **1.24 (0.78–1.98)** | — | — | B |
| Asthma | 95 | Osei (2019) | Asthma | **1.39 (1.08–1.78)** | **1.39 (1.08–1.78)** | — | — | M |

| Area | Ref # | Study | Endpoint | **Fig 2 DU/CC (95% CI)** | **Fig e2 EC vs non-use (95% CI)** | Fig e4 CC vs non-use | Fig e3 DU vs non-use | Model* |
|---|---|---|---|---|---|---|---|---|
| Asthma | 110 | Schweitzer (2017) | Asthma | **1.48 (1.24–1.77)** | **1.48 (1.24–1.77)** | 1.23 (0.92–1.64) | — | M |
| Asthma | 116 | Sun (2024) | Asthma | **1.46 (0.94–2.27)** | **1.46 (0.94–2.27)** | — | — | M |
| Asthma | 117 | Tackett (2020) | Wheezing/cough | **1.35 (0.53–3.42)** | **1.35 (0.53–3.42)** | 1.21 (0.57–2.58) | — | M |
| Asthma | 118 | Tackett (2023) | Bronchitis | **1.55 (1.18–2.04)** | **1.55 (1.18–2.04)** | — | — | M |
| Asthma | 119 | Tanski (2022) | Wheezing/cough | **1.25 (0.80–1.96)** | **1.25 (0.80–1.96)** | 2.80 (2.25–3.48) | — | M |
| Asthma | 121 | To (2023) | Asthma | **1.21 (0.95–1.54)** | **1.21 (0.95–1.54)** | 0.96 (0.73–1.27) | — | M |
| Asthma | 122 | Tran (2020) | Asthma | **1.04 (0.92–1.17)** | **1.04 (0.92–1.17)** | — | 1.41 (1.21–1.64) | M |
| Asthma | 123 | Varella (2022) | Asthma | **1.41 (0.85–2.34)** | **1.41 (0.85–2.34)** | 1.99 (1.52–2.60) | — | M |
| Asthma | 125 | Walker (2021) | Asthma | **1.06 (0.40–2.81)** | **1.06 (0.40–2.81)** | 1.13 (0.59–2.15) | — | M |
| Asthma | 135 | Wills (2022) | Asthma | **1.20 (1.06–1.35)** | **1.20 (1.06–1.35)** | 1.35 (1.27–1.44) | — | M |
| Asthma | 137 | Xie (2020b) | Asthma | **1.32 (0.95–1.83)** | **1.32 (0.95–1.83)** | — | — | M |
| COPD | 32 | Barrameda (2021) | COPD | **1.83 (1.56–2.15)** | **1.83 (1.56–2.15)** | — | — | B |
| COPD | 35 | Bhatta (2020) | COPD | **1.44 (0.79–2.62)** | **1.44 (0.79–2.62)** | 5.79 (1.64–20.44) | — | M |
| COPD | 53 | Cook (2023b) | COPD | **1.10 (0.72–1.68)** | **1.10 (0.72–1.68)** | 1.63 (1.16–2.27) | — | M |
| COPD | 65 | Goldberg Scott (2023) | Respiratory symptoms | **0.96 (0.71–1.30)** | **0.96 (0.71–1.30)** | — | — | M |
| COPD | 104 | Qeadan (2023) | Respiratory symptoms | **1.11 (0.97–1.27)** | **1.11 (0.97–1.27)** | — | — | M |
| COPD | 115 | Strong (2018) | Respiratory symptoms | **1.39 (1.06–1.83)** | **1.39 (1.06–1.83)** | 1.54 (1.43–1.66) | — | M |
| COPD | 137 | Xie (2020b) | COPD | **1.57 (1.08–2.29)** | **1.57 (1.08–2.29)** | — | — | M |
| Oral | 23 | Alamer (2024) | Loose/lost tooth | **2.27 (1.54–3.35)** | **2.27 (1.54–3.35)** | 2.05 (1.51–2.79) | — | S |
| Oral | 29 | Atuegwu (2019b) | Periodontitis/gum disease | **1.58 (1.06–2.35)** | **1.58 (1.06–2.35)** | — | — | M |
| Oral | 45 | Chaffee (2021b) | Dry mouth | **1.40 (0.69–2.84)** | **1.40 (0.69–2.84)** | 1.92 (1.38–2.68) | — | M |
| Oral | 48 | Cho (2017) | Periodontitis/gum disease | **1.00 (0.71–1.40)** | **1.00 (0.71–1.40)** | 0.98 (0.81–1.18) | — | M |
| Oral | 71 | Huilgol (2019) | Loose/lost tooth | **1.78 (1.38–2.29)** | **1.78 (1.38–2.29)** | 2.23 (2.04–2.44) | — | M |
| Oral | 72 | Jeong (2020) | Periodontitis/gum disease | **2.33 (1.58–3.44)** | **2.33 (1.58–3.44)** | 1.99 (1.69–2.53) | — | M |
| Oral | 89 | Mohajeri (2023; labelled 2013) | Loose/lost tooth | **0.82 (0.14–4.74)** | **0.82 (0.14–4.74)** | — | — | E |
| Oral | 108 | Silveira (2022) | Periodontitis/gum disease | **1.15 (0.89–1.48)** | **1.15 (0.89–1.48)** | 1.33 (1.11–1.60) | — | M |
| Other | 65 | Goldberg Scott (2023) | Hospitalization/ED | **1.17 (1.05–1.30)** | **1.17 (1.05–1.30)** | — | — | M |
| Other | 131 | Wiener (2020) | Sleep disorder | **1.82 (1.18–2.80)** | **1.82 (1.18–2.80)** | — | — | M |
| Other | 112 | Smith (2023) | Atopic dermatitis | **1.35 (1.16–1.58)** | **1.35 (1.16–1.58)** | — | — | M |
| Other | 21 | Agoons (2021) | Bone fracture | 1.43 (0.84–2.44) | 1.43 (0.84–2.44) | 1.63 (1.18–2.25) | — | B |

| Area | Ref # | Study | Endpoint | **Fig 2 DU/CC (95% CI)** | **Fig e2 EC vs non-use (95% CI)** | Fig e4 CC vs non-use | Fig e3 DU vs non-use | Model* |
|---|---|---|---|---|---|---|---|---|
| Other | 86 | McBride (2021) | Not breastfeeding | 1.59 (1.06–2.38) | 1.59 (1.06–2.38) | 2.04 (1.79–2.38) | — | M |
| Other | 65 | Goldberg Scott (2023) | Cancer | 0.80 (0.41–1.56) | 0.80 (0.41–1.56) | — | — | M |
| Other | 70 | Hong (2021) | Oral HPV | 2.97 (1.25–7.06) | 2.97 (1.25–7.06) | 1.33 (0.57–3.08) | — | M |

Model: source model, as defined in Section A2.4.

#### A2.4 How the source studies model exposure

We classified the source model behind each of the 125 entries as multivariate only (M: EC and CC as two separate indicators, no interaction), stratified only (S: mutually exclusive groups), both (B), or an EC-only contrast with no CC or DU arm (E). For 107 entries the code is carried over from the earlier iteration of the meta-analysis (Glantz, Nguyen and Oliveira da Silva, NEJM Evidence 2024, Table S2, “Model” column), matched by author, year and disease area. Table A2.3 cross-tabulates the codes against the status of each entry.

**Table A2.3. Source model by DU/CC status of the 125 entries**

| 2026 DU/CC status | Entries | Multivariate only (M) | Stratified only (S) | Both (B) | EC-only contrast (E) |
|---|---|---|---|---|---|
| EC substituted for DU/CC | 58 | 48 | 1 | 7 | 2 |
| Stratified (3 arms measured) | 41 | 0 | 41 | 0 | 0 |
| Other DU/CC source | 26 | 3 | 13 | 10 | 0 |
| **All entries** | 125 | 51 (41%) | 55 (44%) | 17 (14%) | 2 (2%) |

Of the 58 substituted entries, 48 come from multivariate-only sources, which is the case the imputation rule was designed for; the other 10 come from sources that reported stratified estimates (7 both, 1 stratified only) or no CC or DU arm at all (2). All 41 stratified (three-arm) entries come from stratified-only sources.

#### A2.5 The multiplicative assumption was asserted rather than tested, and its interval was transferred

*The rule.* The supplement to the meta-analysis states the basis for substitution directly:

> “Because the odds associated with e-cigarette use and cigarette use compared to no product use are independent in the multivariate logistic regressions, the e-cigarette OR is the marginal OR of e-cigarette use over no product use, controlling for cigarette smoking. Therefore, it is also an estimate of the OR of dual use (e-cigarettes plus cigarettes) compared to smoking alone.”[2]

Independence here is a property of the regression specification, not a finding from the data (Appendix 1, Section A1.2). **The reasoning is circular: independence is assumed because the model was specified that way, and that assumption is then the premise for the substitution**. No interaction was tested in 55 of the 58 substituted entries, and many of the source studies identify no dual-use group at all (Table A2.1).

*The one sensitivity analysis addresses a different question.* Under the heading “Sensitivity analysis of assumption that ORecig and ORcig are independent”, the supplement notes that the two odds ratios “are not independent because both use the same group of nonusers of either e-cigarettes and cigarettes as the same reference group”, and adjusts the standard error for a correlation of about 0.9 between the two estimates. That is correlation between two estimators arising from a shared referent. It affects only standard errors, and the results (Table e11) are for the EC-versus-CC comparison rather than the DU-versus-CC comparison that the imputed entries feed. It is not effect-measure modification, and it carries no information about whether the effect of EC use differs by smoking status. Treating smoking as a confounder to be adjusted for, rather than as a potential effect modifier, cannot establish that the two effects are independent. This matters because the two exposures are strongly co-associated: most adults who use EC currently or formerly smoked, particularly in the older cohorts most at risk of disease. A model that constrains the EC effect to be identical at every level of smoking carries smoking-associated risk into the EC coefficient, then applies it to dual users. The direction of the resulting bias is predictable: among smokers who vape, vaping intensity is inversely related to smoking intensity, as documented in an earlier meta-analysis co-authored by Glantz (Wang et al., 2021)[11] and shown directly in Appendix 1, Section A1.4.

*The origin of the independence claim: Alzahrani (2018).* The Methods report that the interaction term “was not significant ($p=0.214$), so the final logistic regression model does not include an interaction. The lack of a significant interaction suggests that the effects of e-cigarettes and conventional cigarettes on having had an MI are independent of each other.” Asked subsequently to examine the association among never smokers, the authors replied that “We do not need to perform this type of analysis … because we used multivariable analysis which is adjusted for confounding factors including smoking.” No confidence interval for the interaction is reported, and no analysis establishes what interaction the study could detect; failure to reject the null is not evidence for it. That single non-rejection is carried as a standing premise across 58 entries from studies with different designs, exposures and populations.[12,13]

***Where the interaction was tested, it was found.***

- **Critcher and Siegel (2021) fitted the interaction that Alzahrani et al. omitted, in the same journal, using the same survey and covariates over a larger sample (NHIS 2014–2019, $N = 175,546$), and found it significant ($\chi^2(9) = 17.94$, $P = .036$ adjusted; $P < .001$ unadjusted), with the association present among every-day and some-day smokers but absent among former and never smokers.**[14]
- **Barrameda (2020) reported that the EC association was “significantly modified by tobacco use”: stratified adjusted odds for every-day EC users were 4.36 (1.76–10.77) among never smokers against 1.47 (1.13–1.92) among current smokers. Figure 2 carries 1.83, the whole-sample estimate for every-day EC use.**[15]
- **Delmas (2024) fitted an EC × CC interaction and found it significant for chronic bronchitis ($P = .002$). Figure 2 carries 1.27, the estimate from the main-effects model, which assumes the interaction away. The authors also report DU against CC from stratified analyses (about 1.3), and the estimates are prevalence ratios, not odds ratios.**[16]

***Where it could not have been tested.*** **Goldberg Scott (2023), the most cited reference in the meta-analysis (5 of the 125 entries), fits both an EC and a CC term. No interaction was fitted, and with 9 myocardial infarctions, 13 strokes and 9 cancers among all current EC users, none could have been estimated usefully. Nor can the result be checked, because the study never identifies dual users as a group. Only about a third of current EC users belong to the DU category the Figure 2 entries purport to describe, so roughly three events of each type fall there. Estimates from such models are unreliable when there are too few outcome events for the number of covariates.**[5,17]

***Where there was no dual-use group.*** In 7 of the 125 entries (five multivariate, two stratified), the source study had no group of current EC-plus-CC dual users, yet Figure 2 reports a DU/CC value for each: three excluded current smokers (Lim 2024; Osei 2019b; Mohajeri 2023), two never identified dual users as a group (Sun 2024; Alamer 2024), and two labelled a different group as dual use (Bin Hamdan 2024, use of any two tobacco products; Wang 2023, which includes former smokers who now vape) (Table A2.4).

**Table A2.4. Entries whose source study had no group of current EC-plus-CC dual users, yet a DU/CC value is reported in Figure 2**

| Study | Figure 2 value | Status | Finding |
|---|---|---|---|
| Sun (2024) | 1.46 | EC substituted | Exposure groups are no vaping, nicotine-only vaping, cannabis-only vaping and “dual vaping” (nicotine plus cannabis, not EC plus CC). Combustible tobacco enters only as covariates; there is no CC or EC-plus-CC estimate. 1.46 is nicotine-only vaping against no vaping. |
| Lim (2024) | 1.38 | EC substituted | Two groups only: never smokers and current vapers who formerly smoked. No current smokers or dual users; smoking history is fully confounded with vaping. |
| Osei (2019b; Asthma) | 1.39 | EC substituted | Never smokers only (fewer than 100 lifetime cigarettes); no smokers or dual users. |
| Mohajeri (2023; labelled 2013) | 0.82 | EC substituted | Never smokers only, with no CC or DU arm. The value is not reported in the paper; it is reproduced exactly as the crude odds ratio for ever having loose teeth, non-regular EC use against never, from Table 1 counts: (29/483)/(157/2164) = 0.83. Regular use against never would give 0.37 (1 case in 38). |
| Alamer (2024) | 2.27 | EC substituted | One categorical variable, tobacco product used in the past five days (none, cigarettes, cigars, e-cigarettes), with no dual-use category and no statement of how multiple-product users were classified. 2.27 is an adjusted incidence-rate ratio for the number of missing teeth (negative binomial), not an odds ratio. |
| Bin Hamdan (2024) | 1.23 | Stratified | Five exclusive ever-use groups; “poly-tobacco” is current or past use of any two or more products (for example cigarettes and cigars), not EC-plus-CC dual use. The meta-analysis treated it as DU. Groups combine current and former use. |
| Wang (2023) | 1.38 | Stratified | “Dual/poly” use is current EC use plus ever smoking 100 cigarettes or any cigar, pipe or smokeless use, so it includes former smokers who now vape exclusively; the CC arm used is “other tobacco users”. |

*The transferred confidence interval.* Each substituted entry inherits the confidence interval of the EC estimate, which describes how precisely the EC coefficient was estimated in its own study and carries no term for the multiplicative premise. In a multivariate model that coefficient pools exclusive vapers against non-users with dual users against exclusive smokers, so its interval is narrower than a direct DU/CC estimate on the dual users alone would be; in the illustration of Appendix 1, Table A1.1, the imputed interval is 37% narrower and receives 2.6 times the weight. The meta-analysis therefore converts an untested assumption into weight in the pooled DU/CC estimate. The same EC coefficients also enter its comparison of EC users with non-users (Figure e2), so for these 58 entries the pooled DU/CC estimate partly restates the pooled EC estimate rather than adding independent evidence about dual users.

#### A2.6 Does the EC odds ratio predict the measured DU/CC? (main-text Figure 2)

##### A2.6.1 Classification of the 125 entries

Figure 2 of the meta-analysis reports 125 DU-versus-CC odds ratios. We classified each by its relation to the EC, CC and DU odds ratios reported for the same study and outcome in the meta-analysis’s supplementary Figures E2 (EC versus non-use), E3 (DU versus non-use) and E4 (CC versus non-use). Fifty-eight entries are the EC odds ratio substituted for DU/CC, with its confidence interval (listed in Table A2.2). Forty-one entries have all three odds ratios against a common non-use referent, and their Figure 2 value equals OR(DU) ÷ OR(CC). The remaining 26 carry a DU-versus-CC value reported in, or derived from, the source study; they lack the three odds ratios needed to test the product rule, and in four of them the value appears to be the DU-versus-non-use odds ratio (Table A2.7).

#### A2.6.2 Stratified studies

For these 41 entries, the EC, CC and DU odds ratios were all measured in the source study (Table A2.5); they are the data in main-text Figure 2B and 2C.

**Table A2.5. The 41 stratified (three-arm) entries – measured values** (OR DU/CC = OR(DU) ÷ OR(CC))

| Area | Study | Outcome | aOR EC | aOR CC | aOR DU | DU/CC |
|---|---|---|---|---|---|---|
| CVD | Berlowitz (2022) | Composite (CHD, MI, stroke, CVD) | 1.00 | 1.53 | 1.54 | 1.01 |
| CVD | Falk (2022) | Myocardial infarction | 0.98 | 2.84 | 3.84 | 1.35 |
| CVD | Gathright (2019) | Heart failure | 1.49 | 0.92 | 1.76 | 1.91 |
| CVD | Hirschtick (2022) | Myocardial infarction | 0.61 | 1.99 | 1.84 | 0.92 |
| Stroke | Falk (2022) | Stroke | 1.06 | 2.11 | 2.40 | 1.14 |
| Stroke | Hirschtick (2022) | Stroke | 1.74 | 2.26 | 1.12 | 0.50 |
| Stroke | Parekh (2020a) | Stroke | 0.69 | 1.59 | 2.91 | 1.83 |
| Metabolic | Cook (2023a) | Hypertension | 1.00 | 1.21 | 1.15 | 0.95 |
| Metabolic | Falk (2022) | Hypertension | 1.24 | 1.38 | 1.66 | 1.20 |
| Metabolic | Shi (2022) | Hypertension | 1.51 | 1.39 | 1.45 | 1.04 |
| Asthma | Alnajem (2020) | Asthma | 1.85 | 1.73 | 1.92 | 1.11 |
| Asthma | Cordova (2022) | Asthma | 0.80 | 0.80 | 0.80 | 1.00 |
| Asthma | Li (2020) | Wheezing/cough | 1.68 | 2.75 | 2.83 | 1.03 |
| Asthma | Mattingly (2023) | Asthma | 1.50 | 1.71 | 1.23 | 0.72 |
| Asthma | Patel (2023) | Asthma | 1.25 | 1.68 | 1.54 | 0.92 |
| Asthma | Reddy (2021) | Wheezing/cough | 1.17 | 1.78 | 2.22 | 1.25 |
| Asthma | Sargent (2022) | Asthma | 1.05 | 2.34 | 2.13 | 0.91 |
| Asthma | Schneller (2020) | Wheezing/cough | 1.44 | 3.93 | 1.52 | 0.39 |
| Asthma | Sompa (2022) | Wheezing/cough | 1.20 | 1.60 | 3.60 | 2.25 |
| Asthma | Williams (2023) | Asthma | 1.12 | 0.79 | 0.68 | 0.86 |
| Asthma | Wills (2019) | Asthma | 1.27 | 1.27 | 1.26 | 0.99 |
| Asthma | Yao (2024) | Asthma | 0.37 | 2.23 | 1.47 | 0.66 |
| COPD | Mukerjee (2023) | Respiratory symptoms | 1.49 | 1.85 | 2.37 | 1.28 |
| COPD | Parekh (2020b) | COPD | 1.37 | 3.28 | 5.07 | 1.55 |
| COPD | Paulin (2022) | COPD | 1.36 | 1.92 | 1.99 | 1.04 |
| COPD | Wills (2019) | COPD | 2.58 | 2.98 | 3.92 | 1.32 |
| COPD | Xie (2020a) | COPD | 1.47 | 3.80 | 4.39 | 1.16 |
| Oral | Akinkugbe (2019) | Poor oral health | 1.11 | 1.50 | 1.72 | 1.15 |
| Oral | Chaffee (2022) | Poor oral health | 1.28 | 1.76 | 1.80 | 1.02 |
| Fetal growth | Hawkins (2021) | Small for gestational age | 0.78 | 2.30 | 1.93 | 0.84 |
| Fetal growth | Wang (2020) | Small for gestational age | 2.40 | 2.40 | 2.30 | 0.96 |
| Fetal growth | Wen (2023a) | Low gestational weight gain | 0.99 | 1.26 | 1.18 | 0.94 |
| Fetal growth | Wen (2023b) | Small for gestational age | 1.68 | 2.51 | 1.68 | 0.67 |
| Other | Bin Hamdan (2024) | Smell or taste disorder | 1.38 | 1.17 | 1.44 | 1.23 |
| Other | Christian (2023) | Sleep disorder | 0.99 | 1.15 | 1.28 | 1.11 |
| Other | Gaiha (2020) | COVID-19 | 1.91 | 1.53 | 6.84 | 4.47 |
| Other | Moyers (2023) | COVID-19 | 1.30 | 0.64 | 0.77 | 1.20 |
| Other | To (2023) | Hospitalization/ED | 1.73 | 1.72 | 2.13 | 1.24 |
| Other | Wang (2023) | General health | 1.62 | 1.33 | 1.84 | 1.38 |
| Other | Xie (2020c) | Difficulty concentrating | 1.96 | 1.49 | 2.07 | 1.39 |
| Other | Zhu (2023) | Sleep apnea | 0.84 | 1.38 | 1.78 | 1.29 |

Two of the 41 entries compare groups that are not EC-plus-CC dual use (Bin Hamdan 2024, “poly-tobacco”; Wang 2023, “dual/poly” use; Table A2.4). They are retained in the main analysis because the meta-analysis treats them as DU. Excluding them strengthens the result: imputation would then overstate the measured excess 2.5-fold (23.4% against 9.2%), against 2.4-fold (24.5% against 10.2%) with all 41 (main-text Figure 2B).

##### A2.6.3 Excess odds by disease area

Table A2.6 gives the values behind main-text Figure 2C and the main-text summaries. Excess odds are the geometric mean of DU/CC minus 1. Within the 41 stratified (three-arm) entries, imputation would have given an excess of 24.5% against the 10.2% measured, a 2.4-fold overstatement. The 58 entries actually imputed have an excess of 35%, 3.5 times the measured excess; because these are different studies, that gap combines the bias of the method with differences in which studies were imputed. Per-area values rest on two to 24 entries and are descriptive.

**Table A2.6. Excess odds of DU over CC use by disease area (geometric mean of DU/CC − 1, %)**

| Area | Imputed entries, n | Imputed, excess % | Stratified entries, n | Imputation applied to the same entries, excess % | Measured, excess % |
| --- | --- | --- | --- | --- | --- |
| CVD | 6 | +40 | 4 | -3 | +25 |
| Stroke | 2 | +63 | 3 | +8 | +1 |
| Metabolic | 4 | +45 | 3 | +23 | +6 |
| Asthma | 24 | +25 | 12 | +15 | -7 |
| COPD | 7 | +31 | 5 | +60 | +26 |
| Oral | 8 | +45 | 2 | +19 | +8 |
| Fetal growth | 0 | — | 4 | +33 | -16 |
| Other | 7 | +48 | 8 | +41 | +48 |
| **All** | 58 | +35 | 41 | +25 | +10 |
| **All** | +10 (41) | | +18 (67) | +13 (63) | |

##### A2.6.4 Tests

*Agreement between the imputed and measured values.* Regressing log(DU/CC) on log(EC OR) across the 41 entries gives a slope of 0.17 (95% CI -0.17 to 0.52; $P = 0.31$), $r = 0.16$ and $R^2 = 0.03$. The fit is on the log scale because odds ratios are ratios and because the product rule is the identity line on that scale. The slope is a weak test on its own. The variance of ln EC odds ratio across the 41 entries (0.137) is no larger than the mean sampling variance of those estimates (0.137), so the between-entry variance of the true EC odds ratio is indistinguishable from zero, and a near-zero slope and correlation would be expected whether or not the substitution were valid. The comparison of excess odds (Section A2.6.3) is therefore the primary test, and the pooled ratio below a secondary check.

*Pooled ratio (secondary check).* For each entry we formed the ratio of the observed DU odds ratio to the product of the EC and CC odds ratios and pooled its logarithm by inverse variance: 0.89 (95% CI 0.82 to 0.97; $P = .010$), with no detectable heterogeneity ($I^2 = 0\%$; $Q(40) = 39.6$, $P = .49$). The ratio equals measured DU/CC divided by the EC odds ratio, so it is the weighted mean vertical distance of the points from the identity line in main-text Figure 2B.

#### A2.7 Entry-level errors: transcription errors and superseded values

In four entries the Figure 2 value matches the DU-versus-non-use odds ratio rather than the measured DU/CC ratio derivable from the source (Table A2.7). All four inflate the reported DU/CC. In a fifth entry (Alzahrani 2018), Figure 2 uses the original estimate although a published correction revised it upward (from 1.79 to 2.11).

**Table A2.7. Apparent transcription errors in Figure 2 DU/CC values**

| Ref # | Study | Endpoint | Figure 2 value (DU/CC) | DU vs non-use in source | Correct DU/CC | Basis |
|---|---|---|---|---|---|---|
| 57 | Elo-Eghosa (2025) | CVD composite | 2.03 (1.69–2.44) | 2.03 | 1.21 | Current exclusive CC 1.68, DU 2.03 against non-use |
| 83 | Lu (2024) | Hypertension | 1.83 (0.90–3.71) | 1.83 | 1.46 | Table 2, Model 3: CC only 1.25, dual 1.83 against never use of either |
| 16 | Hedman (2018) | Respiratory symptoms | 4.03 (3.23–5.02) | 4.03 | 1.58 | DU aOR used instead of DU/CC ratio |
| 98 | Parekh (2020b) | Asthma | 2.11 (1.61–2.76) | 2.11 | 1.42 | DU aOR used instead of DU/CC ratio |
| | | | | | Corrected EC | |
| | Alzahrani (2018) | MI | 1.79 (1.20-2.67) | | 2.11 (1.24–3.58) | A published correction (Am J Prev Med 2019;57(4):579–584) revised the adjusted estimates to 2.11 (1.24–3.58) for daily EC use and 2.93 (2.40–3.58) for daily smoking.<br>*Separately, in Fig 1, EC/CC has the same value and CI as the next entry, (Berlowitz 2022).* |

#### A2.8 Study-level quality, by domain

The ROBINS framework groups sources of bias in non-randomised studies into how cohorts are defined, how exposure is characterised, and how outcomes are selected and measured. Several features of the source studies bear on each.

*Cohort definition.* Samples labelled EC users routinely contain people who formerly or currently smoke, so the coefficient attributed to EC carries residual smoking exposure. By the meta-analysis’s own accounting, 45 of 142 odds ratios (32%) controlled for former smoking in any form. Two cardiovascular entries report no significant association with smoking itself (Concern #2, Section A2.1.2).

*Exposure.* Exposure enters most analyses as a binary or three-level indicator, and few source studies measured the intensity or duration of either exposure. In the 2024 iteration, 39 of 124 odds ratios accounted for former smoking, 6 adjusted for smoking duration or pack-years, and 69 used non-current use (which includes former users) as the referent (2024 supplement, Table S5). In the 2026 set, 27 of 125 entries (22%) come from sources reporting any breakdown by vaping frequency, and only 5 (4%) report DU separately by vaping frequency.

*Outcomes and events.* Several entries rest on very few events (Goldberg Scott 2023, Section A2.5; Alzahrani 2023, below).

*Alzahrani (2023): age confounding with a linear term.* This study was newly added to the cardiovascular pool in 2026, where it contributes to the EC-versus-non-use and EC-versus-CC comparisons. It rests on 12 myocardial infarctions over eight years of NHIS (2014–2021) among EC-using never smokers. The EC users had a median age of 28 and the non-users 50; in the same NHIS sample, the 12 EC-using never smokers reporting an MI had a median age of 57 (three aged 18–30 and nine aged 50–80). Adjusting with a single continuous age term assumes a log-linear age–MI relationship across the whole range, whereas MI risk rises roughly exponentially with age. Where exposure falls with age (younger adults vape more) and the outcome rises steeply with age, a linear term leaves residual confounding in the direction of a positive odds ratio. Between ages 28 and 57 the baseline difference is of the order of tenfold, too large for a linear term to absorb with sparse events. The analysis also does not establish whether EC initiation preceded the MI diagnosis, which matters most at older ages, or adjust for cannabis co-use. We performed this analysis independently and afterwards found that it replicated a published critique (Plurphanswat N, Selya A, Rodu B. Cureus 2024;16(3):e57119).
